# Stratified Fairness in Skilled Nursing Facility Risk Prediction

**DOI:** 10.64898/2026.12.11.26369455

**Authors:** Ari Katsav, Gaurav Sharma, Itai Schalit, Gill Bejerano

## Abstract

Skilled nursing facilities (SNFs) care for some of the most medically vulnerable patients in the United States, making equitable performance of clinical risk prediction models that steer early clinical intervention particularly important. We ask whether these models identify deteriorating patients equally across demographic and socioeconomic groups. We develop a fairness audit that evaluates each trained model on its live deployment data, using the Cherian & Candès (2024) statistical fairness framework to certify equal opportunity (recall) across gender, race, and Area Deprivation Index (ADI). Every assessed subgroup is certified fair or indeterminate, with no subgroup flagged as unfair during deployment. Indeterminate results reflect wide confidence intervals from limited events. Since live deployment data takes time to accumulate, we also test each model on held-out data available immediately after training. The test-batch results match, with no subgroup flagged as unfair. We further argue that SNF fairness audits must stratify by stay-type as pooled audits conflate model behavior with stay-type composition and combine short- and long-stay patients whose ADI must be calculated from different addresses (home vs. facility). Conditional on the clients audited and the statistical fairness framework specified, we find no evidence of unfairness in the Saiva AI training pipeline or its live deployments: no subgroup is flagged unfair, and recall disparities cluster near zero. We provide source code to aid any similar clinical risk prediction tool in early detection, and mitigation, of training or deployment fairness deviations.

## Introduction

Fairness in medicine has long been a major challenge because medical knowledge is often derived from studies conducted on specific populations and then generalized to broader groups (Sirugo et al., 2019). Treatments, diagnostic tools, and risk prediction models that perform well in one cohort may produce different outcomes when applied to populations with different genetic backgrounds, environmental exposures, socioeconomic conditions, or healthcare access. As a result, healthcare interventions can inadvertently benefit some groups more than others, leading to disparities in care and outcomes (Vyas et al., 2020). This highlights the importance of ensuring that research populations are diverse and representative (National Academies of Sciences, Engineering, and Medicine, 2022a). Similar concerns arise in artificial intelligence, where models trained on biased or unrepresentative data may produce unfair outcomes, making fairness a critical consideration in both medicine and AI (Obermeyer et al., 2019). Risk prediction models are used to identify skilled nursing facility (SNF) patients who require early intervention. This study audits Saiva AI’s risk prediction models (Burnett et al., 2024, and its continuation, 2026), which generate predictions for over 100,000 patients daily, rank them by estimated risk, explain the sources of their concern, and recommend actions to mitigate impending deterioration. Figure 1 shows a sample of the daily report sent for all at-risk patients to every SNF, populated with a fictitious patient: an 86-year-old man with pulmonary artery disease, mild heart failure, COPD (GOLD stage 3), and insulin-treated type 2 diabetes, for whom the system warns of deteriorating lung function.

**Figure 1:**
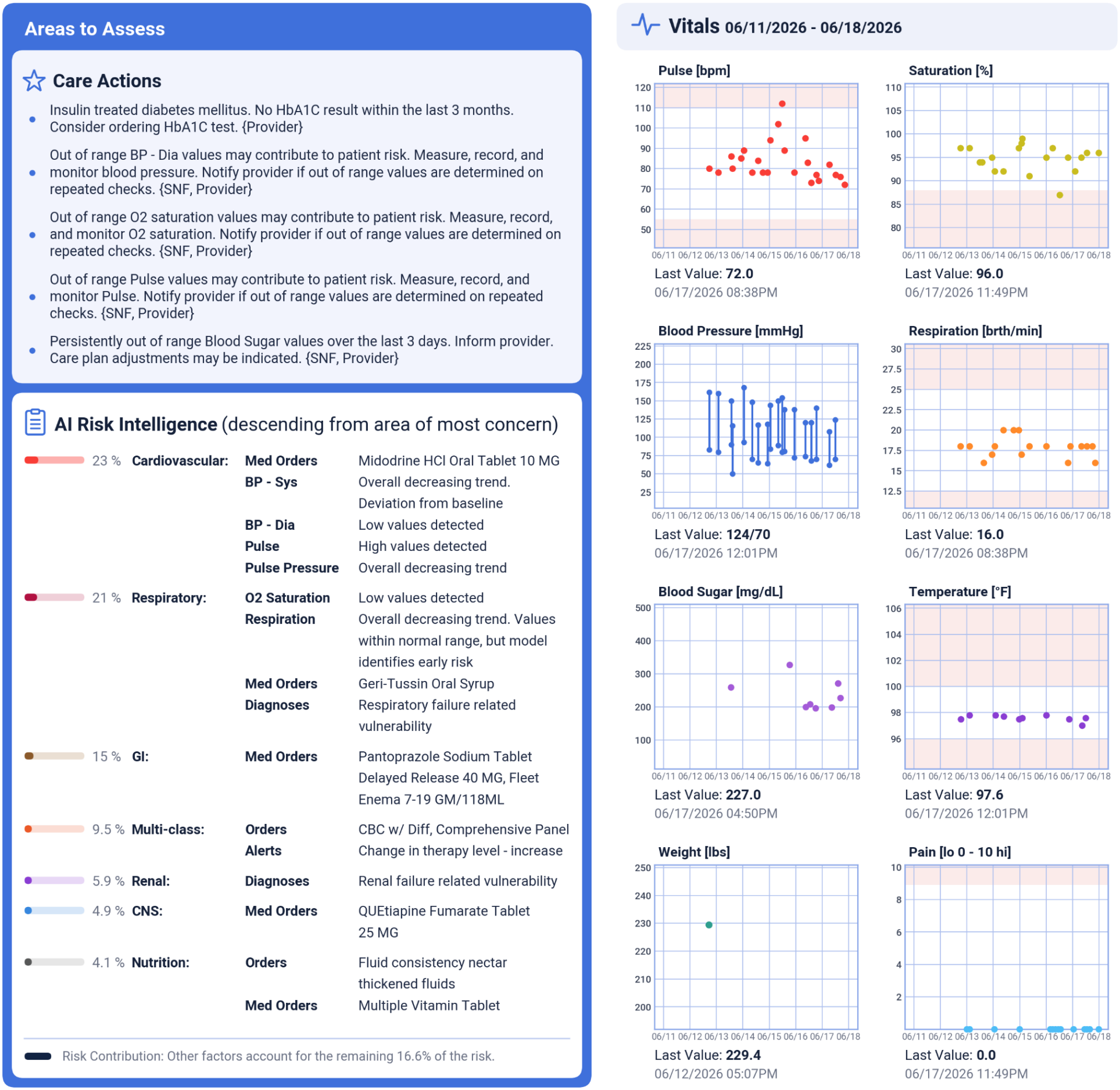
Sample Saiva AI Daily Report

These models help clinicians prioritize patients at risk for adverse events, preventing patient decline and allowing facilities to lower unplanned transfer rates. The utility of these models also raises an important question: do the models treat all patients fairly across demographic and socioeconomic groups?

The study of model fairness is prevalent across clinical fields, especially with the growing involvement of machine learning models (Chen et al., 2023), while structured auditing of deployed clinical models is a formalized safety practice (Liu et al., 2022) and has been used to assess sociodemographic bias in a hospital early warning system (Colacci et al., 2025). Model fairness is not fixed during deployment: fairness gaps can form or shift during a model’s deployed lifetime (Davis et al., 2025), motivating audits which run on live data rather than only during development. Early fairness auditing largely compared subgroup performance metrics one at a time (Seyyed-Kalantari et al., 2021), but this approach lacks statistical guarantees and inflates false discoveries when many subgroups are examined. Statistical aspects of fairness audits have received little attention (Singh et al., 2023), though more recent work provides simultaneous inference across all subgroups: the Cherian & Candès framework we adopt is a current instance (Cherian & Candès, 2024). Fairness audits applied to skilled nursing facilities additionally face the structural heterogeneity of SNF populations (National Academies of Sciences, Engineering, and Medicine, 2022b). Short- and long-term patients differ in clinical status, length of stay, acuity, and documentation practices (Harris-Kojetin et al., 2019). These factors understandably reduce recall rates when the EHR is the main source of information, motivating a stay-type stratified audit.

In this study, we audit equal opportunity (Hardt et al., 2016) across gender, race, and ADI for multiple Saiva AI clients, treating each client’s model as a separate audit and using the simultaneous-inference framework of Cherian and Candès (2024). Each model is assessed on both held-out test data and live deployment. We argue that SNF fairness audits must account for stay-type before making fairness claims, since pooled audits conflate model behavior with stay-type composition and mix home- and facility-based ADI.

### Hypothesis

Null hypothesis (H_0_): at least one analysis-eligible subgroup exhibits a clinically meaningful disparity in recall. For each analysis-eligible subgroup G, we define the recall gap ε(G) as subgroup recall minus population recall, calculated within the same client and stay-type stratum. With a prespecified fairness margin m = 0.10, H_0_ is that at least one subgroup within an audit has material unfairness, |ε(G)| ≥ m. The alternative hypothesis (H_1_) is that all analysis-eligible subgroups within an audit satisfy practical fairness, |ε(G)| < m.

We adjudicate each subgroup using its simultaneous 95% confidence interval for ε(G): certified fair if the interval lies entirely within [−m, m], flagged as unfair if entirely above or below this interval, and indeterminate if it crosses either boundary. H_0_ is rejected for an audit only if every subgroup in that audit is certified fair.

## Methods

### Data and Cohort

We selected the four largest Saiva AI client organizations by number of facilities considering only post-Covid data (January 2024 to August 2026). For each client we first audited the model on a held-out test batch, then audited its live deployment data. Live deployment data is key to our analysis. However, it takes time to accumulate; test batches, in contrast, are available immediately at the end of training and, if found congruent with live performance, can provide early warning for deviations when future models are trained. Saiva AI trains and deploys a separate internal model for each client to tailor its risk assessments to the strengths and weaknesses of each deployment. We therefore treat each client’s model as an independent audit, reading replication across audits as evidence that findings are from Saiva AI’s shared training pipeline, not any separate deployment. The audit evaluates subgroup disparities in recall using prediction outputs, event records and subgroup labels, without requiring access to model internals. We release the audit code to support the application of the Cherian–Candès framework to similar risk-prediction systems.

Patient data were drawn from the PointClickCare EHR systems of multiple Saiva AI client organizations. We included only clients whose agreements permit use of patient data for machine learning development and research. The Advarra Institutional Review Board determined that this project (PRO04100004) was exempt from IRB review under 45 CFR §46.104(d)(4) on September 4, 2026. Saiva AI complies with all applicable laws and contractual obligations governing the privacy, storage, and use of patient data.

### Protected Attributes

Saiva AI audits three well established protected attributes: gender, race, and Area Deprivation Index (ADI).

Gender is coded Female or Male from patient records. Patients with missing or declined gender are labeled as Unspecified. Unspecified is included for baseline accuracy, not used for claims.

Race is mapped from patient records into eight groups: White, Black or African American, Asian, Hispanic, American Indian or Alaska Native, Native Hawaiian or Pacific Islander, Middle Eastern or North African, and Unspecified. Unspecified is included for baseline accuracy, not used for claims.

ADI is mapped at the Census block group level using the 2023 Neighborhood Atlas ADI (Kind & Buckingham, 2018), national percentile rank. Addresses are geocoded to block group GEOIDs via the Census Geocoder batch API (U.S. Census Bureau, 2024) and joined to the Neighborhood Atlas block-group file (University of Wisconsin School of Medicine and Public Health, 2023). Geocoding uses 2020 Census geography, matching the 2020 block-group boundaries on which the 2023 ADI is built. Block-group ADI national percentile is then binned into tertiles: Low (1–33), Medium (34–66), and High (67–100). We partition into fixed national percentile bins in order to ensure comparability across all client audits.

Nursing home patients have two possible addresses: home address and facility address. Short-term patients most often come to a SNF for a rehabilitation period, after which they are sent home. Long-term patients, in contrast, live at the facility for years or even decades, where they are typically monitored less frequently. Hence, the two populations are tied to different addresses: short-term patients are assigned ADI based on their home address (primary residence) and long-term patients are assigned ADI based on the facility address. Stay type is assigned at each UPT from the payer in effect on the scored day nearest the event: Medicare Part A or managed care indicates short-stay, other payers indicate long-stay. Events with no payer information on record are assigned to neither stratum and are excluded from the stratified audits. Due to these separate ADI methodologies, long-term and short-term patients are never pooled into the same audit when ADI is a protected attribute: we split short- and long-term patients into separate audits.

### Metrics

Our primary fairness metric to verify fairness is equal opportunity (recall): whether the model catches deteriorating patients equally across subgroups (Mackin et al., 2025; Topaz et al., 2025). The adverse event we predict is an unplanned patient transfer (UPT): any transfer recorded as unplanned in the transfer log, regardless of discharge disposition, together with on-premise death. For each UPT event, let L ∈ {0,1} denote whether the patient was flagged by the model. A patient UPT is considered flagged (L = 1) if they were ranked among the top 15% highest-risk patients (Saiva AI’s predefined flagging threshold) on at least one daily prediction during the 4 daily reports up to and including the day of the UPT; otherwise, L = 0. We calculate population recall as the fraction of all UPTs with L = 1. For a subgroup G, we calculate group recall as the same fraction computed over UPTs among patients in G, and the recall gap ε(G) = recall(G) − recall(population). For example, for short-stay patients for one client, 638 UPTs occurred among Black/African-American patients. The model ranked 497 of these impending events in the top 15% (flagged) in at least one of those four daily reports; the group recall is 0.7790. With the population recall for the short-stay patients for this client at 0.7789, we calculate the recall gap ε as 0.7790 − 0.7789 = 0.0001.

### Fairness Framework

We use the fairness framework from Cherian and Candès, “Statistical Inference for Fairness Auditing,” (Cherian & Candès, 2024) and use the authors’ fairaudit package on PyPI. The framework builds confidence intervals that hold simultaneously across many subgroups, so all cells can be examined at once.

We take the disparity framework (Definition 1): ε(*G*) = *E*_*P*_(*L*(*f*(*X*), *Y*)|(*X, Y*)∈ *G*) − θ_*P*_. Each subgroup G has only event positive patients (Y=1), so θ_*P*_ is the population recall and ε(*G*) is the true recall gap that the observed gap estimates, where L is the top-15% flag indicator and θ_*P*_ is its population mean. Within each stay-type stratum, all levels of all three protected attributes (race, gender, and ADI tertiles) form a single candidate collection; intersectional subgroups are not audited. We run a separate simultaneous-inference sweep per client and per stay type. For each audit, we use fairaudit to construct simultaneous confidence intervals for ε(G) across all candidate subgroups from the rescaled bootstrap (Algorithm 2, two-sided per Appendix B.3 in Cherian and Candès (2024)). We use the authors’ recommended defaults: level α = 0.05, threshold p∗ = 0.01, weight w_0_ = ∞, and B = 500 bootstrap samples.

Cells with fewer than 50 events were excluded from verdict assignment under a prespecified stability rule. This cutoff is not a formal power calculation and is not required by the Cherian & Candès framework. Rather, it prevents unstable subgroup recall estimates from receiving actionable fairness labels. Since subgroup recall is a binomial proportion among event-positive cases, its largest possible standard error at n = 50 is approximately 0.071, so ordinary 95% uncertainty is already on the order of ±0.14 before simultaneous-inference adjustment. Smaller cells therefore provide too little information to adjudicate our fairness margin. Such cells are neither certified fair nor flagged unfair; they are excluded from verdict assignment and claims.

### Audit Structure

Each audit operates on event-level data, one row per UPT (Y = 1), so that each event contributes a single observation.

Each audit is restricted to a single stay-type. Within a stratum, θ_*P*_ is the stratum’s population recall and ε(G) is each subgroup’s recall gap relative to it. Each per-stay-type audit therefore carries its own simultaneous 95% coverage guarantee over the subgroups in that stratum.

Each client is audited separately. Findings that replicate across clients are weighted more heavily in the discussion; we do not apply an additional multiplicity correction across clients because each client is a separate deployment and each audit stands on its own.

## Results

### Pooled Audit (Initial)

We first run an initial stay-type pooled audit, the approach our stay-type stratification argument is defined against, before running each client’s audit stratified by stay-type. We chose four clients (labeled 1 – 4) via the criteria in Methods. Each client appears in Table 1 twice: split into a held-out test batch and live deployment. The clients vary in population structure: all have a female-to-male ratio of 1.1–1.4, but their long-to-short stay ratios differ drastically (≈1.2:1 to ≈6.8:1) and their Facility ADI medians span a wide range (12 to 70; higher ADI percentiles mean greater neighborhood disadvantage). By auditing across such different clients, we test fairness against many different population structures.

**Table 1:** Client descriptions and their facilities.

| **Client** | **Mean daily census per facility** | **Facilities (n)** | **Long:short ratio** | **Female:male ratio** | **Facility ADI median [IQR]** |
|---|---|---|---|---|---|
| Client 1 (test) | 96.0 | 44 | 1.9:1 | 1.2:1 | 18 [12–22] |
| Client 2 (test) | 75.0 | 36 | 1.2:1 | 1.4:1 | 12 [5–22] |
| Client 3 (test) | 74.3 | 43 | 6.8:1 | 1.1:1 | 70 [51–93] |
| Client 4 (test) | 116.6 | 75 | 2.8:1 | 1.2:1 | 61 [40–84] |
| Client 1 (live) | 97.6 | 44 | 1.8:1 | 1.3:1 | 18 [12–22] |
| Client 2 (live) | 75.0 | 36 | 1.2:1 | 1.4:1 | 12 [5–22] |
| Client 3 (live) | 82.9 | 44 | 5.7:1 | 1.1:1 | 70 [51–93] |
| Client 4 (live) | 120.4 | 56 | 2.6:1 | 1.2:1 | 68 [41–86] |

Figure 2 shows the test-batch fairness audit for all four clients, one panel per client. Each panel plots the recall gap ε(G) for every subgroup. A subgroup is certified fair when its interval lies entirely within the tolerance band (shaded in green). For the initial audit, stay types are pooled, so ADI cannot be plotted.

**Figure 2:**
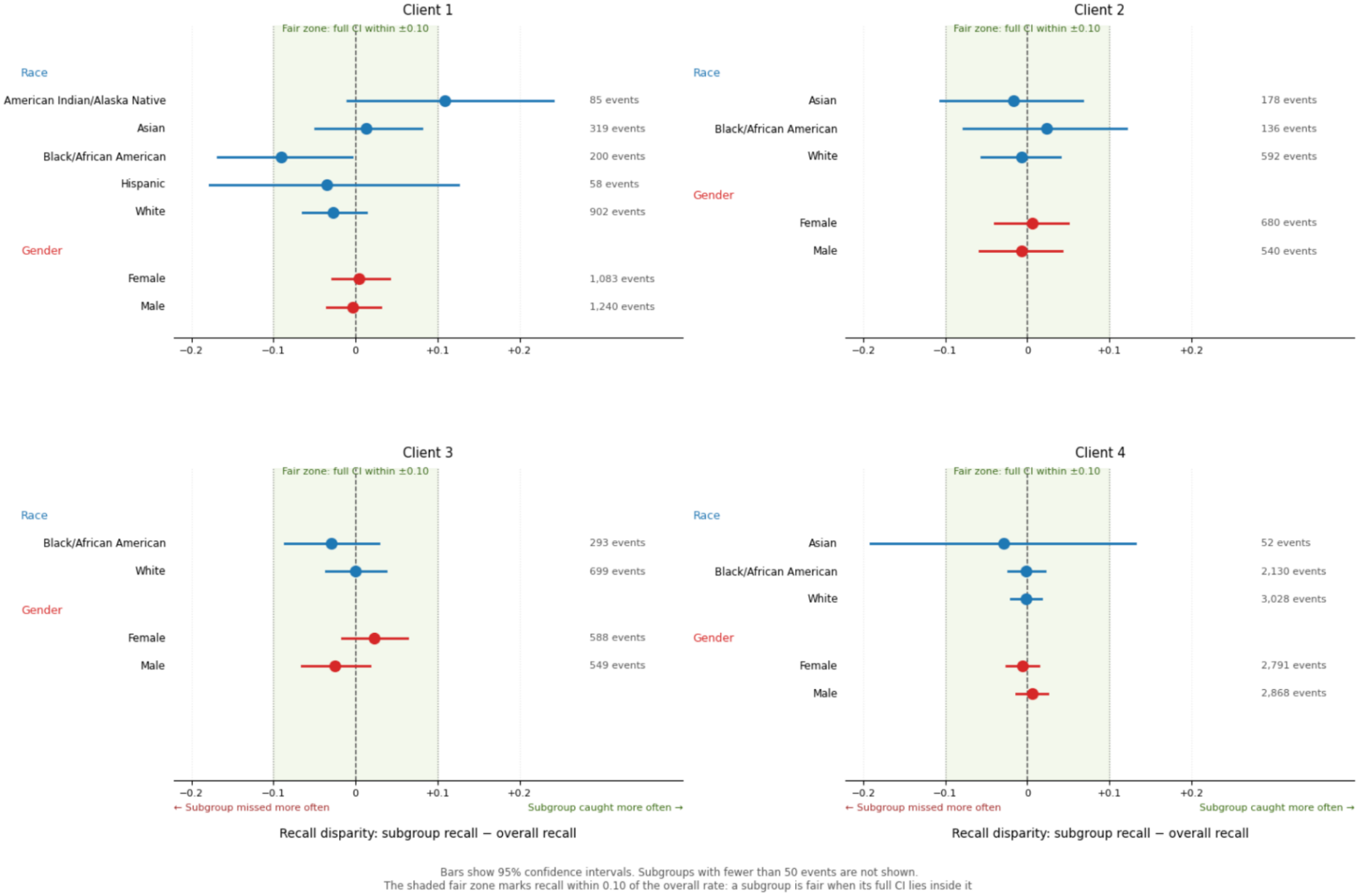
Test Batch Fairness Audits for Clients 1-4

Figure 3 shows that subgroups differ in their stay-type composition, and that stay-type tracks differing recall rates; we plot White and Black/African American patients as examples. Together, they show that a pooled baseline is difficult to interpret, leading to the stratified audit.

**Figure 3:**
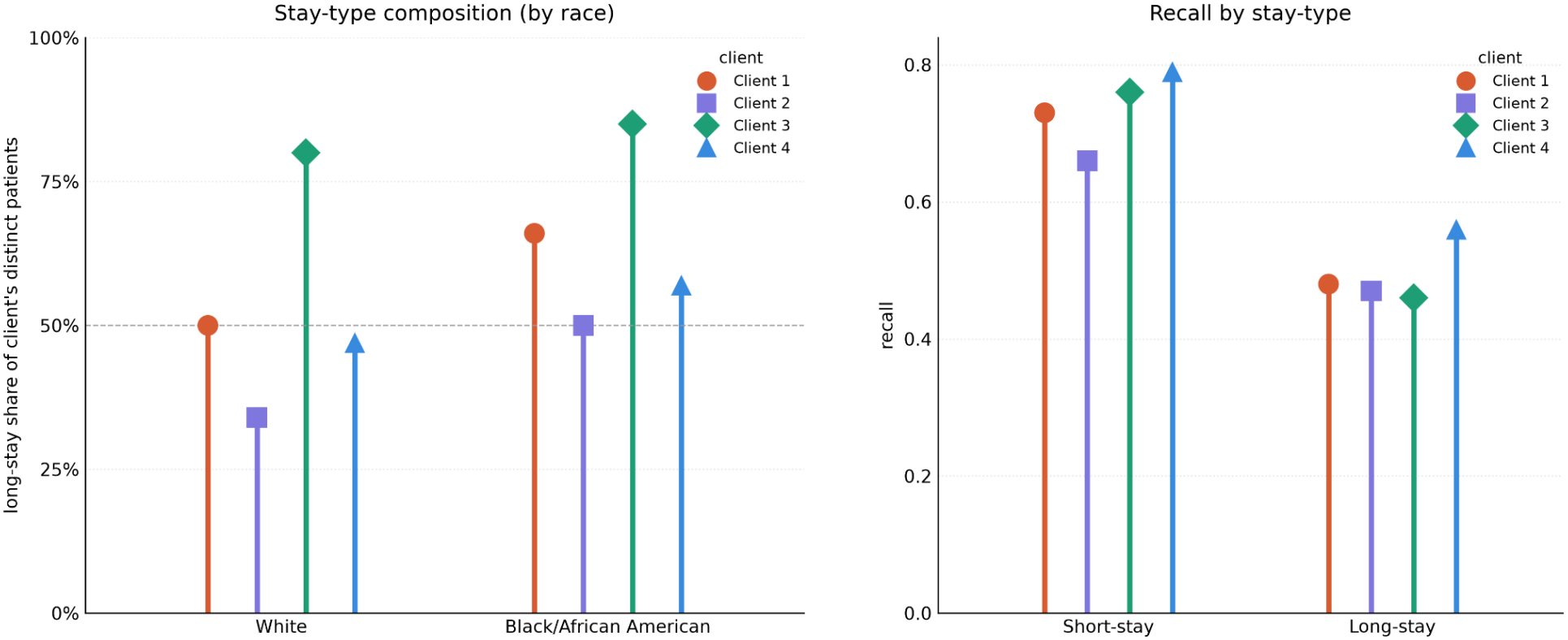
Stay-type Composition Examples and Recall by Stay-type Across Clients

### Stratified Fairness Audit

The stratified fairness audit is split into two audits per client: long-stay and short-stay. Now that long- and short-stay have separate audits, we are also able to consider Area Deprivation Index (ADI). Figure 4 shows all client subgroups across test-batch fairness audits ordered by subgroup size. Subgroup intervals for every client and stay-type are reported in Figure S1. We see that all subgroups are fair or indeterminate. We further see that recall disparities cluster near zero.

**Figure 4:**
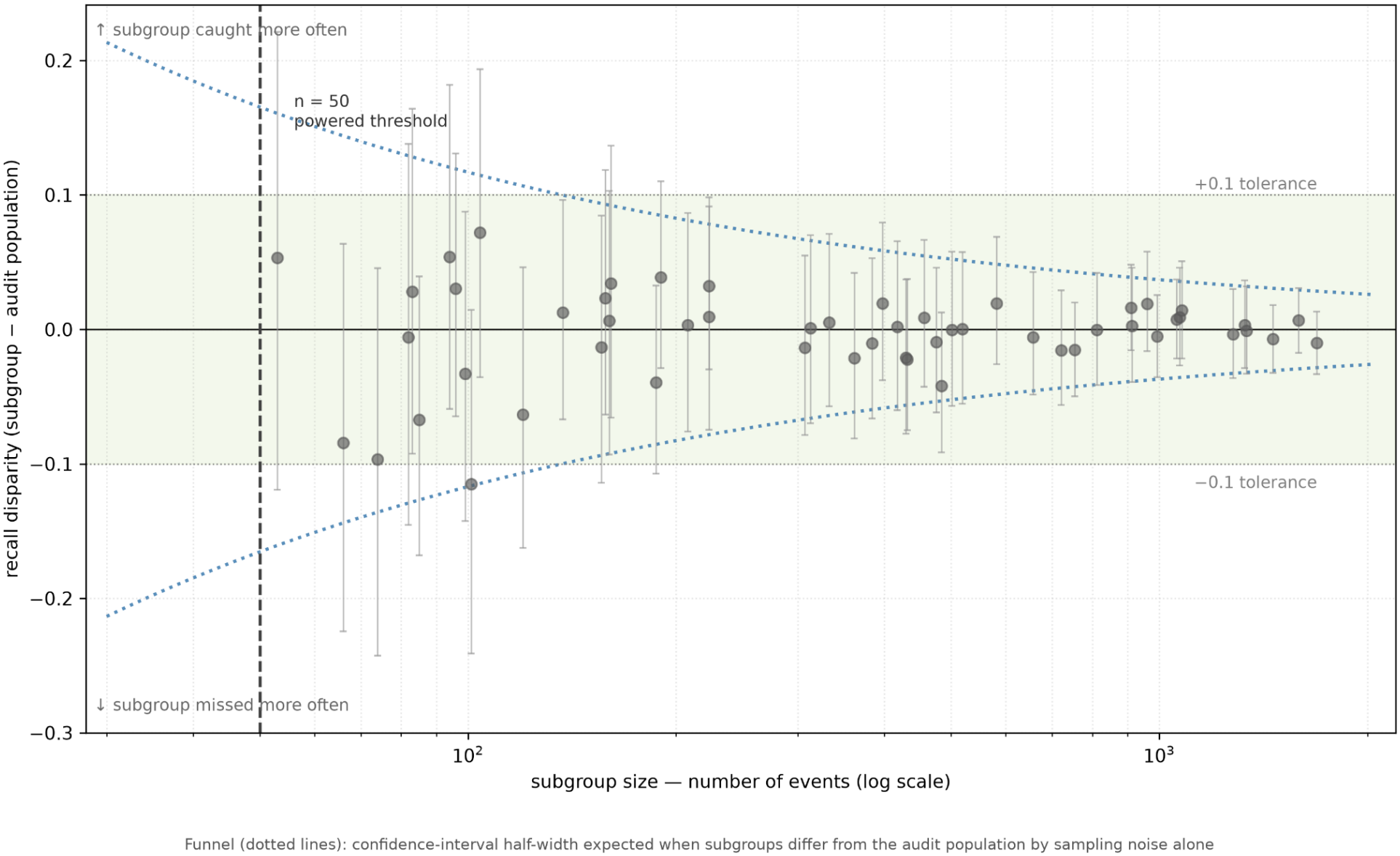
Test Batch Fairness Audit Funnel

### Live Deployment Audit

Although every test-batch subgroup is certified fair or indeterminate, a model’s live deployment can vary from a model’s test results. In order to audit live performance as well, we run fairness audits on the clients’ live deployment data. Figure 5 shows all client subgroups across live deployment fairness audits ordered by subgroup size. Subgroup intervals for every client and stay-type are reported in Figure S2.

**Figure 5:**
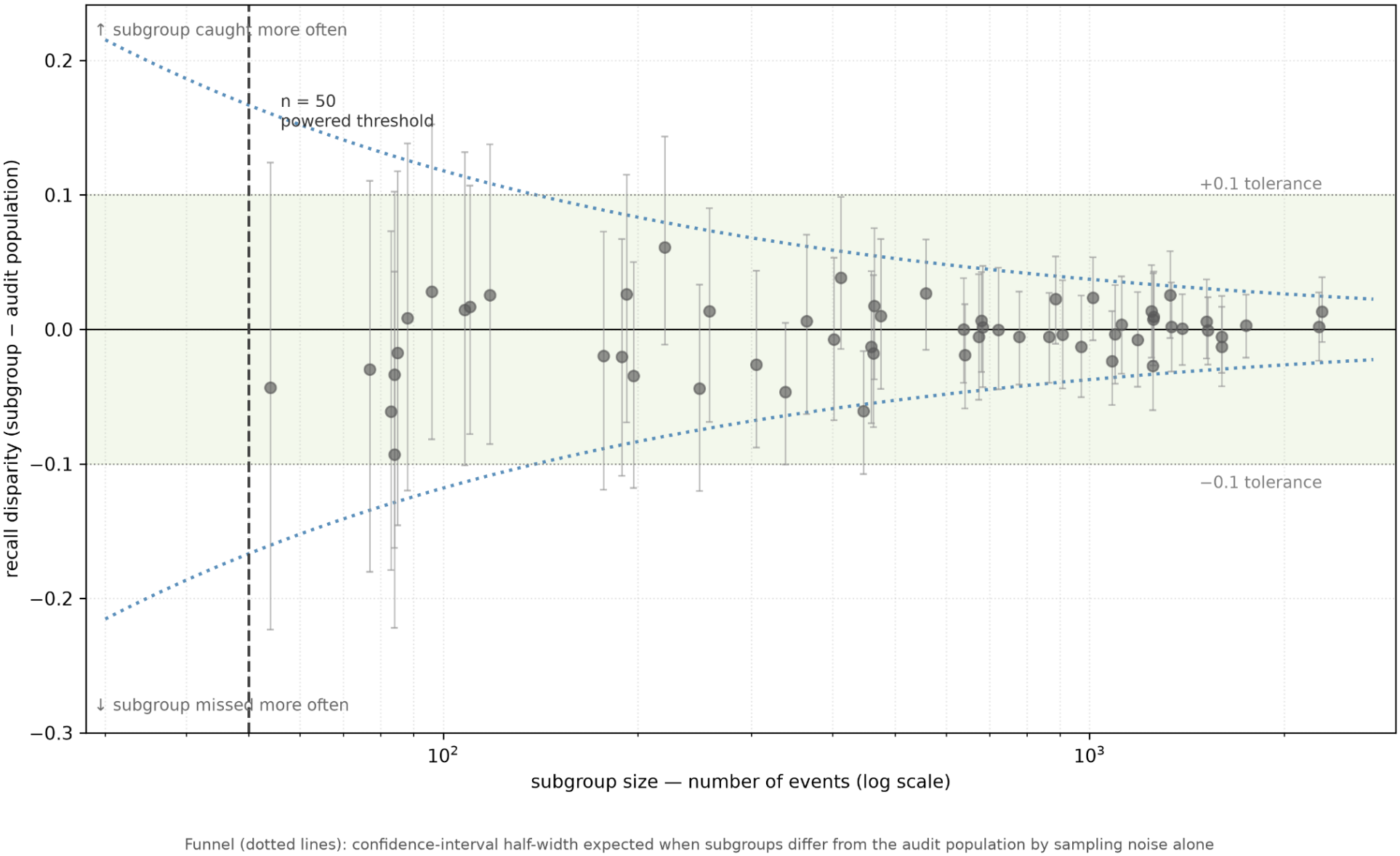
Deployment Fairness Audit Funnel

Across all clients and stay types, the deployment audit matches the test batch audit: all subgroups are certified as fair or indeterminate, and recall disparities cluster near zero. Across the 16 audits (four clients, two stay-types, test batch and live deployment), every subgroup is certified fair in three audits, rejecting H_0_. The remaining audits each contain at least one indeterminate subgroup and no subgroups flagged unfair.

## Discussion

As seen in Figure 2, pooled test-batch audits are fair or indeterminate across all subgroups and clients. Although pooled audits flag no subgroup unfair, stratifying by stay-type is necessary. Short- and long-stay populations have distinctly different base recall rates, and different subgroups have different short- and long-stay patient proportions (Figure 3); pooled subgroup disparity therefore reflects model behavior as well as a subgroup’s stay-type composition (Bonovas & Piovani, 2023). Pooled ADI also conflates two different measurements. Because ADI is a neighborhood-level deprivation measurement (Kind & Buckingham, 2018), the neighborhood tied to a patient must reflect that patient’s circumstances. Short-stay patients’ day-to-day primary residence remains their home, interrupted only briefly by the stay, so their circumstances are tied to their home neighborhood. Long-stay patients’ day-to-day primary residence is the facility, so their circumstances are tied to the facility’s neighborhood. Pooling short- and long-stay patients therefore mixes home-based and facility-based ADI. We believe stratification is needed for valid SNF fairness claims in order for subgroup disparities to be measured against a baseline with a consistent stay-type composition and a coherent ADI address basis.

The stratified test-batch funnel plot (Figure 4) shows that recall-disparity point-estimates scatter around zero, are almost always smaller in magnitude than the confidence-interval half-width expected by sampling noise, and converge to zero as subgroup event counts increase. Stratification does reduce events per subgroup and widen confidence intervals, reflecting a loss of statistical power.

Across the stratified test-batch fairness audits, every subgroup is certified fair or indeterminate. Models that pass test-batch fairness audits may still show unfairness in live deployment (Finlayson et al., 2021): test-batch certification is not enough to certify model deployment fairness. Therefore, we replicated the audit on live deployment data on the same clients. The results for live deployment audits match test-batch audits: every subgroup is certified fair or indeterminate. The live-deployment funnel plot (Figure 5) matched the test-batch funnel plot (Figure 4): recall-disparity point-estimates scatter around zero, are almost always smaller in magnitude than the confidence-interval half-width expected by sampling noise, and converge to zero as subgroup event counts increase. We conclude that under the chosen framework, test-batch and live-deployment audits of the Saiva AI models examined reach the same result for gender, race, and ADI within each stay-type stratum. Since test-batch results matched live results across all four clients, the test-batch audit can serve as an early screen for unfair models before they reach patients.

The four clients chosen for the fairness audits were selected by largest facility count in order to avoid outcome-based client selection bias and increase statistical power. Results then replicated across all four independent models through both test-batch and live deployment. Although replication across four clients is not equal to claiming fairness for all Saiva AI clients, we find no evidence of unfairness in Saiva AI’s training pipeline.

The audit strengthens as deployment events increase. Over time, the model is deployed for longer and events accumulate: confidence intervals tighten and indeterminate subgroups resolve. The audit is not meant to be a one time check but a consistent safeguard which becomes more determinate as the model continues to be monitored (Feng et al., 2022; Feng et al., 2025). Continuous monitoring will assess fairness drift over the deployment timeline, tracking if deployed fairness is sustained rather than relying on a single snapshot (Davis et al., 2025). Implementing the methodology we developed here across all Saiva AI model training and deployments will assure continued monitoring for fairness, triggering corrective action whenever a deviation is detected (as consistent with recommendations found in Mackin et al., 2025).

## Limitations

Because the event we monitor is relatively rare, and individual facilities and even entire clients are relatively small, many of the fairness audit results are underpowered or indeterminate. As noted in the Discussion, the funnel plots indicate that indeterminate verdicts reflect limited events: as events increase, indeterminate verdicts resolve into determinate verdicts. These indeterminate verdicts represent a limit on what we can certify as fair, not evidence of unfairness.

We test for fairness both before and after model deployment. Once the model is deployed, staff may act on its alerts, and their interventions may prevent some flagged UPTs, evenly or unevenly across the different subgroups we test for fairness, affecting both recall itself and our recall gap analysis (Feng et al., 2024).

Our application satisfies the Cherian & Candès framework’s regularity conditions. First, *L*(*f*(*X*), *Y*) is bounded, taking values in {0,1} as the top-15% flag indicator. Second, *L*(*f*(*X*), *Y*) − θ_*P*_ is non-constant over at least one non-empty subgroup. Third, the candidate collection is finite and therefore has finite Vapnik-Chervonenkis (VC) dimension. Under these conditions Theorem 4’s simultaneous coverage guarantee applies: all subgroup CIs jointly cover their true ε(G) with probability converging to 1 − α (here 0.95). However, Cherian & Candès further assume i.i.d. observations, which our event-level SNF data - like most real field tests - only approximate. Patients with multiple UPTs contribute correlated events, and events are clustered within facilities that share staff, documentation practices, and transfer protocols. This dependence may cause the bootstrap confidence intervals to underestimate uncertainty. Widening intervals around unchanged point estimates cannot produce an unfair flag, but could move certified-fair subgroups to indeterminate. Consequently, the audits that reject H_0_ are the results most sensitive to this assumption.

## Conclusion

To the best of our ability to test it, no subgroup in any audit is flagged unfair, and many subgroups are certified fair. Stay-type stratification should be standardized across all SNF fairness auditing, not only in this report, since a pooled verdict cannot separate model behavior from stay-type composition. To make this standardization actionable, we release our audit pipeline for general use. Given a per-patient-day table recording whether each patient was flagged on that day’s report, the adverse-event outcome within the 4-report window, stay type, and protected-group labels, our code can be reused to audit similar risk prediction tools. Continued monitoring as events accumulate will resolve indeterminate subgroups and provide early alerts for corrective interventions.

## Data Availability

The data used in this analysis that determined the results presented here are not publicly available. The dataset comprises health information from residents of skilled nursing facilities that is aggregated and fully de-identified. Requests for data may be considered only as permitted by applicable law.

https://github.com/saivaairesearch/fairness-audit

## Code availability

The custom code written for this audit is available on GitHub at https://github.com/saivaairesearch/fairness-audit. The audit applies the fairaudit package (Cherian & Candès, 2024), with adaptations described in Methods.

## Acknowledgments

We thank Aleks Sheynkman, Boris Silantev and Hod Stern for technical help. We are grateful to the participating facilities and their residents.

## Author contributions

A.K. designed the study, analyzed and interpreted the data, developed code, prepared the table and figures, and wrote the manuscript and supplementary material. G.S. advised on study design, edited the manuscript, and reviewed the code. I.S. advised on study design and edited the manuscript. G.B. designed the study, supervised the project, interpreted the data, and edited the manuscript. All authors read and approved the final manuscript.

## Supplemental figures

**Figure S1:**
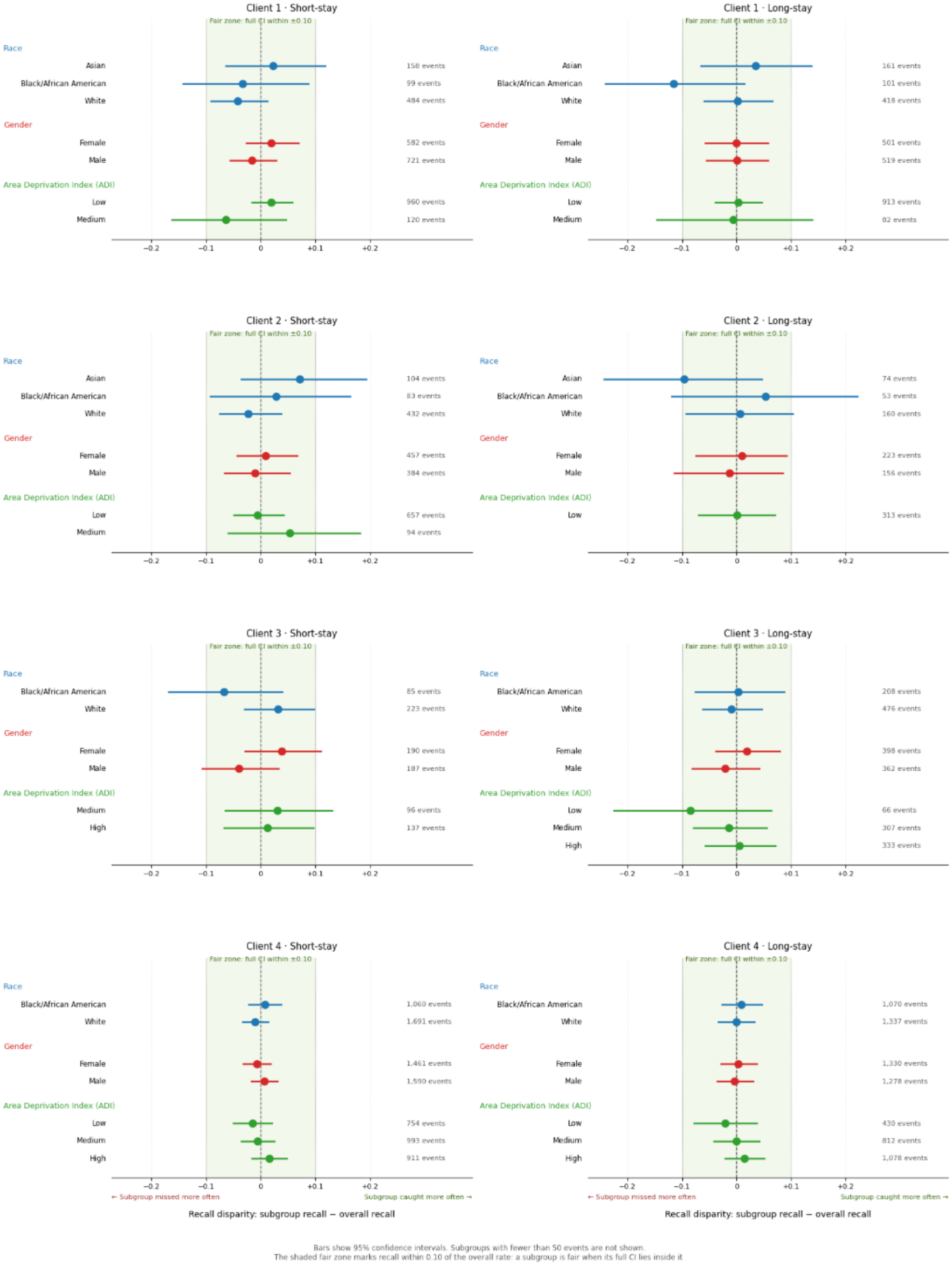
Test Batch Fairness Audits.

**Figure S2:**
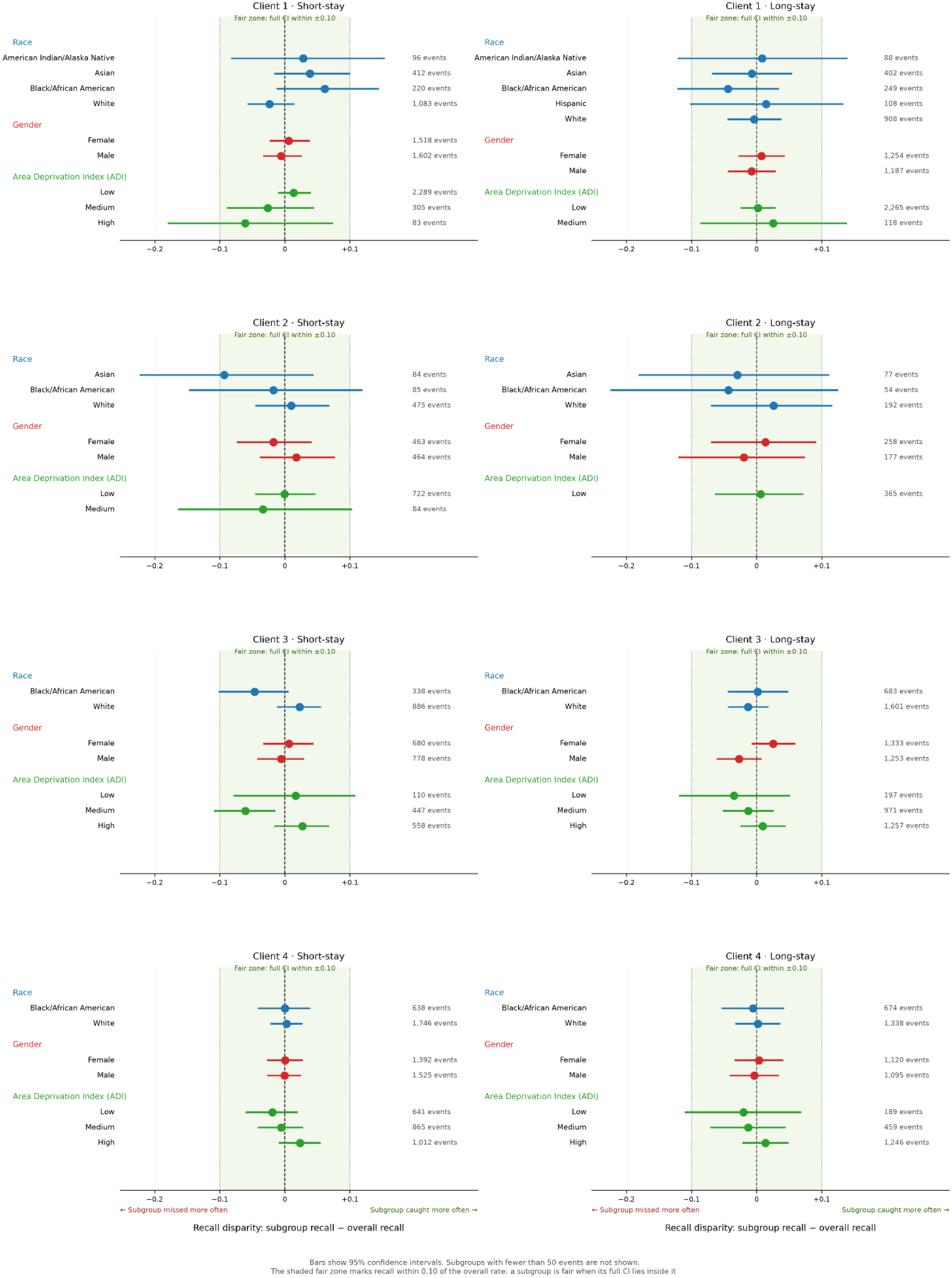
Live Deployment Fairness Audits.

